# Estimating COVID-19 vaccine effectiveness within populations with varied immune histories: a comparative cohort study using conventional and causal inference approaches

**DOI:** 10.64898/2026.12.02.26369513

**Authors:** Jade Yangyupei Yang, Jennifer R. Head, Sung Kyun Park, Amy Callear, Matthew Smith, Elie-Tino Godonou, Emileigh Johnson, Arnold S Monto, Emily T Martin

**Affiliations:** Epidemiology Department, University of Michigan School of Public Health

## Abstract

**Background:** Estimating COVID-19 vaccine effectiveness (VE) against mild and moderate infection after repeated vaccination and prior SARS-CoV-2 infections during Omicron waves is challenging, given heterogeneous immune histories and time-varying confounding.

**Methods:** We analyzed data from a prospective household cohort in Michigan with active surveillance for symptomatic SARS-CoV-2 infection. Participants were followed for 180 and 300 days after vaccine rollout from 2022–23 through 2025–26. We estimated overall and annual VE using Cox regression, weighted marginal structural models (MSM), g-formula, and targeted maximum likelihood estimation (TMLE) with linear and ensemble learning models.

**Results:** Across all periods, crude and baseline-adjusted 180-day VE estimates were 20.5% (95% CI: −4.0–39.3) and 23.6% (−0.4–41.9), respectively. After accounting for prior vaccination and infection histories, 180-day VE was 21.8% (95% CI: −3.6–41.1) using Cox, 25.2% (0.01–44.0) using MSM, 20.7% (1.7–37.6) using the g-formula, and 26.7% (8.7–41.1) and 35.3% (21.7–46.6) using linear and ensemble learning TMLE, respectively. Corresponding 300-day estimates were 20.7% (−1.6–38.1), 24.7% (3.3– 41.4), 19.4% (−4.4–37.8), 21.3% (−2.5–39.6), 18.1% (−1.7–35.3), 24.1% (8.0–37.4), and 31.4% (19.1– 41.8). Annual VE estimates varied across vaccination periods, and overall VE were lower at 300 days. Ensemble learning TMLE yielding the highest overall estimates.

**Conclusions:** COVID-19 vaccination was associated with overall protection against symptomatic SARS-CoV-2 infection, with variation across vaccination periods. Accounting for time-varying prior vaccination and infection histories is important when estimating COVID-19 VE.

## Introduction

Estimating COVID-19 vaccine effectiveness (VE) is essential for informing vaccination recommendations and guiding public health decisions, yet relatively few studies have evaluated VE against mild-to-moderate symptomatic SARS-CoV-2 infection, with most studies focusing on severe outcomes such as hospitalization and death^1–3^. Following the initial primary series of COVID-19 vaccination in the United States, vaccine formulations have been updated to better match the dominant circulating SARS-CoV-2 variants. For 2022-23 season, bivalent mRNA COVID-19 vaccines targeted the ancestral strain and Omicron BA.4/BA.5^4^. For the 2023-24 season, monovalent vaccines targeted Omicron XBB.1.5^5^. For the 2024-25 season, monovalent vaccines targeting the Omicron KP.2 or JN.1 strain, depending on vaccine product^6^. For the 2025-26 season, monovalent vaccines targeted Omicron LP.8.1 or JN.1 strains^7^. Early data from clinical trials have shown strong immunogenicity, with significant increases in neutralizing antibodies against vaccine target subvariants and comparable safety profiles to earlier mRNA vaccines^8^.

However, estimating COVID-19 VE using observational data is challenging, particularly in the Omicron era. While observational studies have consistently shown protection against severe disease and hospitalization, findings suggest a decline in VE against mild-to-moderate or symptomatic infection and less well characterized^1,2^. These uncertainties are particularly relevant in the context of Omicron, where immune escape and prior immunity may substantially modify observed vaccine effects. Multiple waves of immune-evasive variants, prior SARS-CoV-2 infections, and varying vaccine updates have created highly heterogeneous immune histories in the population^9–13^. As a result, individuals differ not only in whether they have been vaccinated or infected, but also in the timing, sequence, formulation, and frequency of these exposures. This complexity induces challenges for real-world VE estimation and the robustness of estimates is potentially threatened by time-varying confounding, treatment–confounder feedback, and misleading infection risk among vaccinated and unvaccinated populations. Prior vaccination may reduce the risk of subsequent infection, while prior infection may influence both the likelihood of receiving subsequent vaccination and the risk of reinfection. Furthermore, VE may vary over time as protection wanes, resulting in VE estimates that depend on the duration of follow-up. Evaluating VE over different follow-up periods, such as 180 and 300 days, may provide insights into both the magnitude and durability of vaccine-associated protection.

Insights from influenza epidemiology provide a useful framework for understanding these dynamics. Prior observational studies suggest that repeated annual influenza vaccination may influence subsequent protection of vaccination against symptomatic influenza infection, although findings have been mixed^14^. In some settings, prior-season influenza vaccination has been associated with reduced effectiveness in later seasons^15–18^, while other studies report no meaningful impact, particularly after accounting for differences in exposure risk and health-seeking behavior^16,19–21^. Because prior vaccination may influence both subsequent vaccination uptake and susceptibility to infection, VE estimates obtained without accounting for prior vaccination history may differ from those obtained after adjustment. As SARS-CoV-2 has entered an endemic phase with repeated annual vaccination and increased prior infection, similar questions arise regarding how heterogeneous vaccination and infection histories influence COVID-19 vaccine effectiveness. In this study, we estimated the effectiveness of COVID-19 vaccination against symptomatic SARS-CoV-2 infection using data from the Household Influenza Vaccine Evaluation (HIVE) prospective cohort in Michigan during four vaccination periods from 2022-23 to 2025-26. We applied adjusted Cox proportional hazards regression and multiple causal inference frameworks to account for time-varying prior vaccination and infection history and present VE estimates across analytic approaches.

## Methods

### Study population and analysis eligibility criteria

We used longitudinal data from the HIVE study collected during the 2022–23, 2023–24, 2024–25, and 2025–26. The design, recruitment, and retention procedures of the HIVE cohort have been described previously^22^. Briefly, the HIVE study enrolls households with at least one child in southeast Michigan and conducts active surveillance for acute respiratory infections including SARS-CoV-2. At enrollment each season, participants or their parents or legal guardians completed a baseline survey collecting demographic characteristics (age, sex, race, and education), household composition, and high-risk medical conditions. Participants completed weekly surveys to report symptoms of acute respiratory illness. When two or more respiratory symptoms were reported, participants were instructed to collect a respiratory swab for laboratory testing. The study protocol was approved by the Institutional Review Board of the University of Michigan School of Public Health.

Participants were eligible for analysis if they were enrolled in HIVE during the respective study season (Table S1). To minimize potential effects of vaccination administered before the study season, a 60-day pre-season washout period was applied. Participants who received a COVID-19 vaccine within 60 days before the start of a study season but had no documented vaccination during that season were excluded from the analysis for that season. Participants who reported receiving a COVID-19 vaccine during the current study season but whose vaccination could not be verified through electronic medical records or the Michigan Care Improvement Registry were also excluded from the analysis for that season^22^. Participants who experienced a SARS-CoV-2 infection within 14 days following COVID-19 vaccination were excluded for that season.

### SARS-CoV-2 vaccination and infection definition

For this analysis, the exposure was COVID-19 vaccination, defined as receipt of a documented COVID-19 vaccine during the respective study season, and modeled as a time-varying exposure over follow-up. Participants were classified as vaccinated from the date of their first documented current-season vaccination onward and as unvaccinated before vaccination or throughout the season if no vaccination was documented. The outcome was symptomatic SARS-CoV-2 infection, defined as RT-PCR-confirmed infection detected through active acute respiratory illness surveillance.

## Data analysis

Analyses were conducted separately for the 2022–23, 2023–24, 2024–25, and 2025–26, and in a pooled analysis of all four periods. Follow-up began at the date of annual COVID-19 vaccine was approved in the U.S. (Table S2) and continued for 180 and 300 days. Participants were followed until the earliest of first symptomatic SARS-CoV-2 infection, loss to follow-up, or completion of the analysis window.

We compared VE estimates at 180 and 300 days post vaccination across five primary model specifications: conventional Cox regression, a weighted Cox marginal structural model (MSM), a Cox-based parametric g-formula, TMLE using generalized linear models (GLM), and targeted maximum likelihood estimation (TMLE) using a non-parametric ensemble learning model (SuperLearner). VE was calculated as 100 × (1 − HR) for conventional Cox regression and MSM, and 100 × (1 − RR) for the g-formula and TMLE.

We used directed acyclic graphs (DAGs) to a priori identify variables that may confound the relationship between vaccination and subsequent infection. Baseline covariates included age, sex, with or without and number of high-risk conditions, number of children in the household. Time-varying exposure history variables included prior SARS-CoV-2 infection and COVID-19 vaccination histories. These variables were parameterized as binary indicators of any prior infection or vaccination as well as a continuous measure for the number of prior infections and vaccinations. Additional model details are provided in the Supplementary Methods.

### Conventional Cox regression

We fitted Cox proportional hazards models with current-season vaccination represented as a time-varying exposure. Models adjusted for baseline characteristics and fixed measures of prior infection and vaccination history (Figure 1a). Household-clustered robust standard errors accounted for dependence within households, including repeated participant observations. All-season models additionally adjusted for study season. Confounding was addressed by directly adjusting for baseline characteristics and prior vaccination and infection histories in the outcome model. This approach is appropriate when the included covariates sufficiently account for confounding of the association between COVID-19 vaccination and symptomatic SARS-CoV-2 infection, but standard covariate adjustment may introduce bias when prior SARS-CoV-2 infection influences both subsequent vaccination uptake and infection risk while itself being affected by earlier COVID-19 vaccination (Figure 1a).

**Figure 1:**
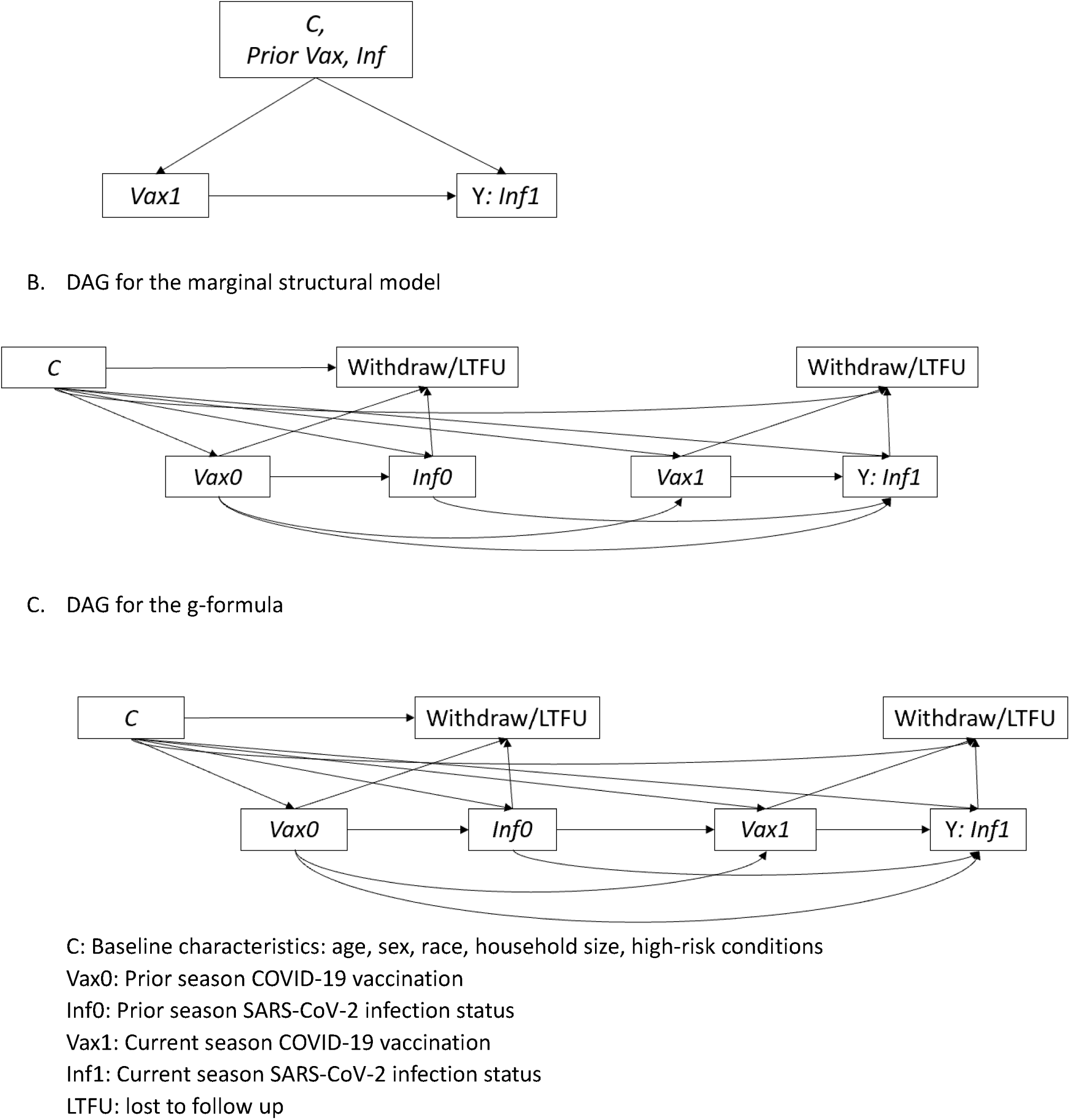
Conceptual framework for the COVID-19 vaccine effectiveness against SARS-CoV-2 symptomatic infection

### Marginal structural model (MSM)

To more completely address confounding of current-season vaccination by prior vaccination and infection history, we implemented MSMs that incorporated probability of treatment weighting (IPTW) and inverse probability of censoring weighting (IPCW)^23^ (Figure 1b). IPTWs were estimated from daily vaccination models conditional on baseline characteristics and prior exposure histories. IPCWs accounted for loss to follow-up conditional on vaccination status and covariates. Joint weights were calculated as the product of IPTW and IPCW. Weighted Cox models estimated HRs with household-clustered robust standard errors. Confounding was addressed through IPTWs, which balance measured characteristics associated with vaccination across exposure groups. When treatment and confounder histories are updated over time, MSMs can address time-varying confounding affected by prior treatment without directly conditioning on those confounders in the outcome model (Figure 1b). IPCW additionally addressed measured predictors of loss to follow-up.

### G-formula

We applied the parametric g-formula using Cox outcome models adjusted for baseline characteristics and prior infection and vaccination histories (Figure 1c). We estimated each participant’s counterfactual cumulative infection risk under vaccinated and unvaccinated exposure scenarios. Infection risks were averaged across participants to obtain standardized risks and RRs. Confidence intervals were estimated using 200 bootstrap samples resampled at the household level. Confounding was addressed by adjusting the outcome model for measured covariates and standardizing predicted infection risks over the observed covariate distribution. G-formula can address treatment–confounder feedback by modeling and simulating changes in confounders under alternative treatment strategies (Figure 1c).

### Targeted maximum likelihood estimation

We used TMLE, a doubly robust method that combines outcome regression with an exposure model for vaccination, to estimate marginal cumulative infection risks and risk ratios^23,24^. We evaluated parametric and nonparametric approaches to estimating these models. The parametric approach used logistic regression for both the outcome and vaccination models. The nonparametric approach used SuperLearner to combine logistic regression, penalized regression, and gradient boosting when available, accommodating nonlinear covariate relationships and interactions while reducing reliance on a single regression model. Both approaches addressed measured confounding by incorporating the same baseline characteristics and prior vaccination and infection histories into both models. Under the required assumptions, TMLE estimates remain consistent if either the outcome or exposure model is correctly specified.

## Sensitivity analysis

Sensitivity analyses: We repeated the conventional regression, MSM, and g-formula analyses using pooled logistic outcome models with daily person-time intervals. All statistical analyses were conducted using R version 4.5.0. TMLE analyses used the “tmle” and “SuperLearner” packages in R^24^.

## Results

### Study population and cohort COVID-19 epidemiology

A total of 875, 1,046, 1,184, and 1,074 participants were included during the 2022–23, 2023–24, 2024–25, and 2025–26, respectively, contributing 4,179 participant-season observations (Table 1). Annual COVID-19 vaccination was documented for 526 (60.1%), 565 (54.0%), 632 (53.4%), and 475 (44.2%) participants, respectively. Across periods, vaccinated participants were older than unvaccinated participants (median age 30–34 versus 14–16 years) and were more likely to have annual influenza vaccination (87–91% versus 44–58%), prior COVID-19 vaccination (72–97% versus 56–68%) and a history of prior SARS-CoV-2 infection (34–46% versus 24–43%). The prevalence of at least one high-risk condition was also higher among vaccinated participants (26–34% versus 17–25%). Median household size was four among vaccinated participants and four to five among unvaccinated participants. Withdrawal or loss to follow-up occurred in 6.6–13.3% of participants per season and was more frequent among unvaccinated participants (9.7–20.2%) than vaccinated participants (2.7–7.4%).

**Table 1.**
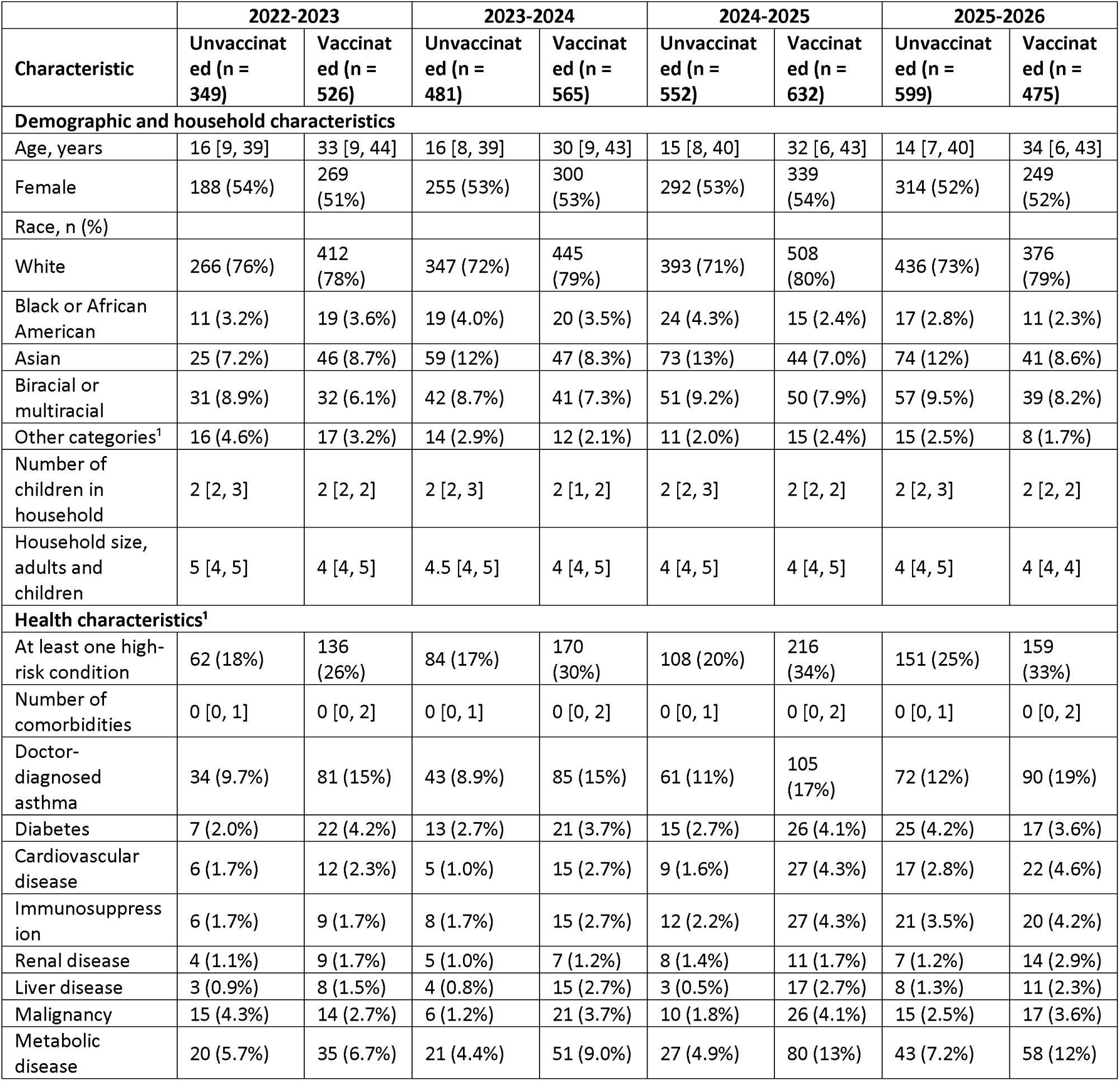
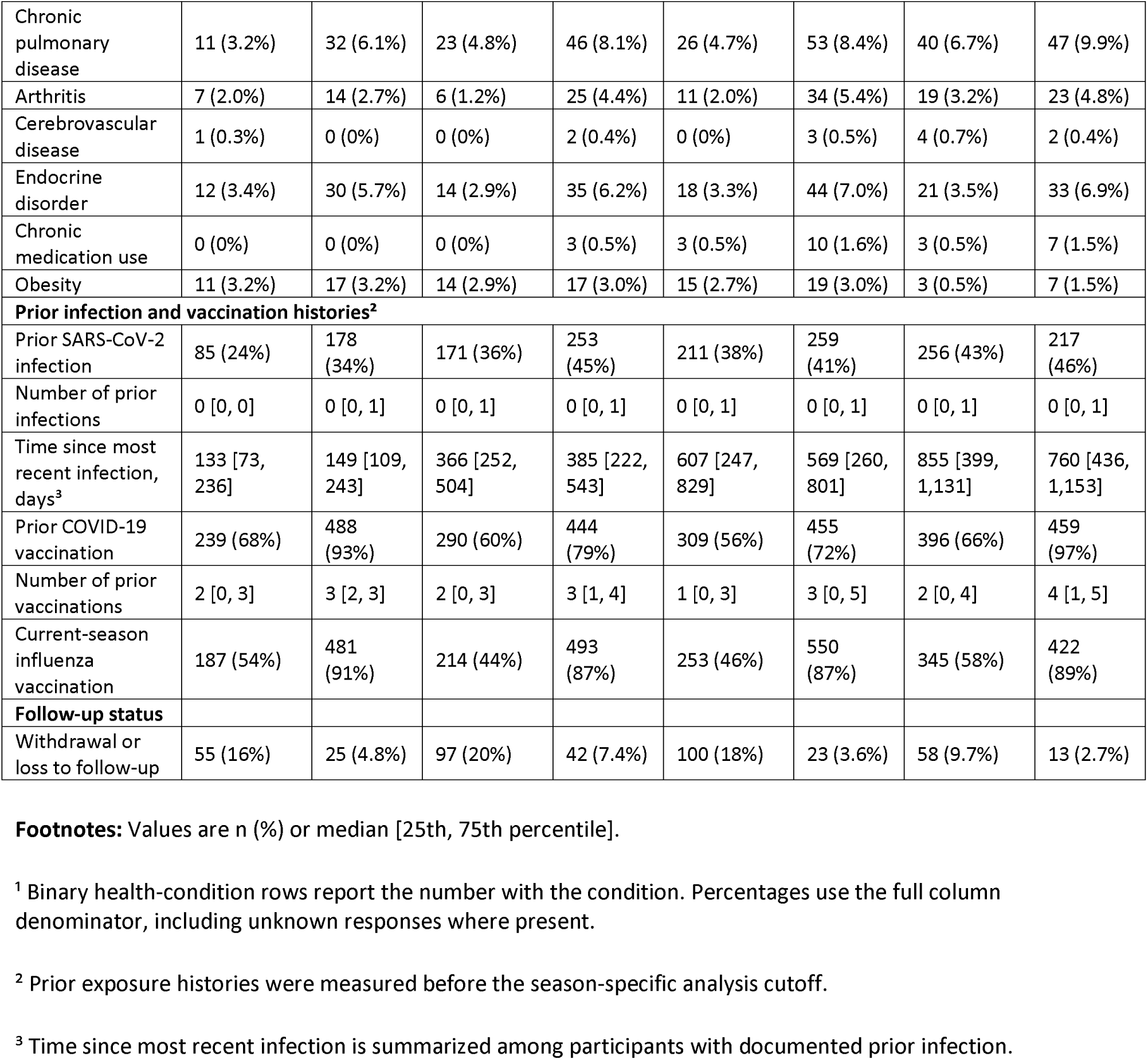
Participant characteristics by respiratory virus season COVID-19 vaccination status in the HIVE cohort, 2022–2026.

We observed 436 symptomatic SARS-CoV-2 infections across all four periods, of which 225 were unvaccinated and 211 were vaccinated (Table 2). Symptom frequencies were similar by vaccination status. The most commonly reported symptoms were congestion (91%), cough (81%), sore throat (74%), fatigue (74%), and headache (61%). Outpatient visits were more frequently reported among vaccinated than unvaccinated participants (7.4% versus 2.5%; p = 0.027). Emergency department or urgent care visits were also more frequent among vaccinated participants, although the difference was not significant at the 95% confidence level (4.9% versus 1.5%; p = 0.069). These patterns may reflect differences in healthcare-seeking behavior by vaccination status, although differences in illness severity, underlying health conditions, or access to care could also contribute. No hospitalizations were reported among the 363 observations with hospitalization data.

**Table 2.**
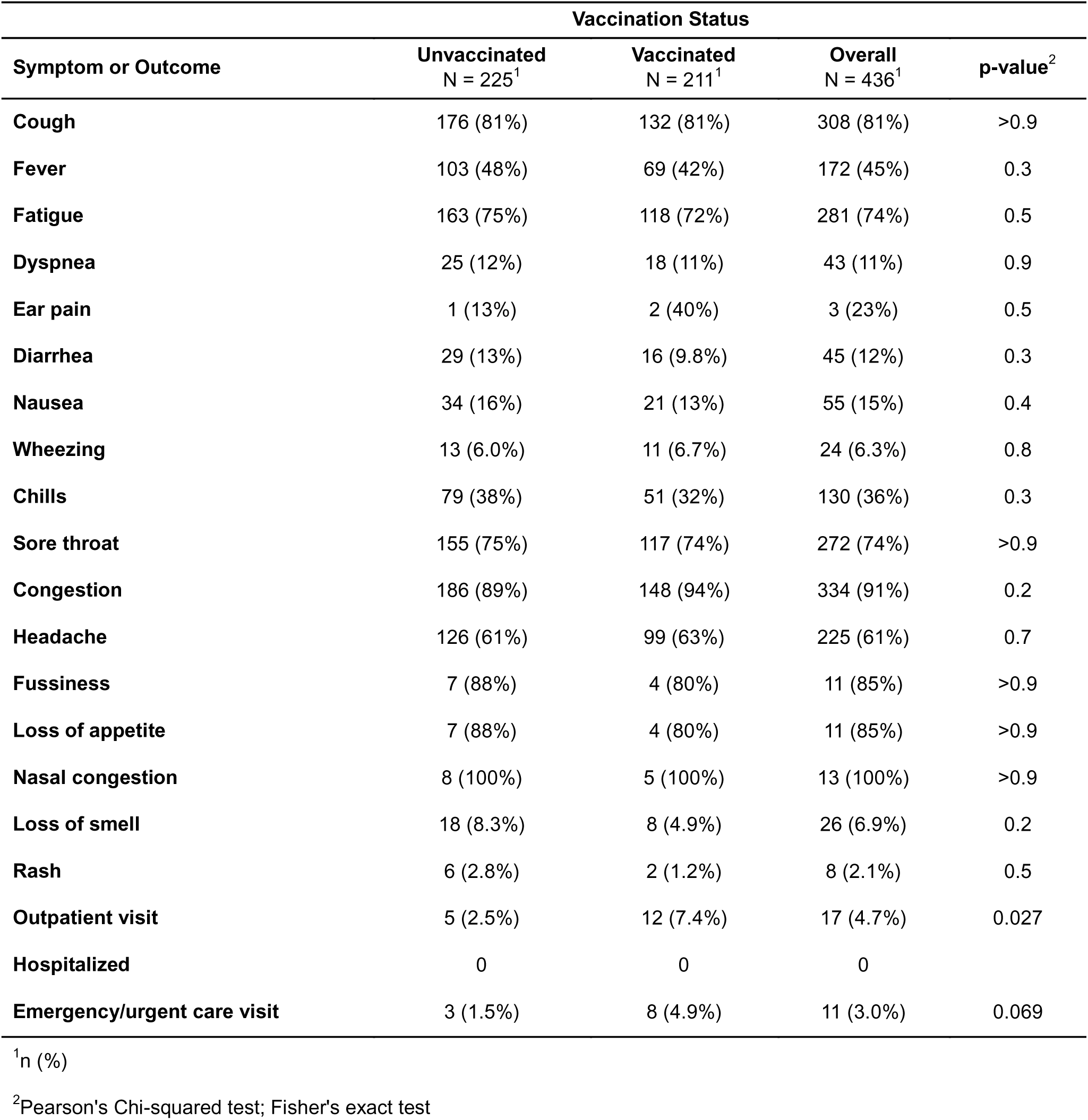
Symptoms and healthcare utilization among participants with SARS-CoV-2 infection, 2022– 2026.

### Vaccine effectiveness within 180 days after vaccine rollout

Within 180 days of annual vaccine rollout, 341 symptomatic SARS-CoV-2 infections were recorded across all four periods. Overall crude incidence was 0.47 (95% CI: 0.39–0.56) per 1,000 vaccinated person-days for and 0.47 (95% CI: 0.41–0.53) per 1,000 unvaccinated person-days (Table 3, Figure S1). Across all four vaccination periods, VE estimated using Cox regression was 20.5% (95% CI: −4.0–39.3%) before adjustment for individual and household characteristics and 23.6% (−0.4–41.9%) after adjustment for baseline characteristics alone, without accounting for prior vaccination or infection histories. After accounting for prior vaccination and infection histories, VE pooled across all periods was 21.8% (95% CI:−3.6–41.1%) using conventional Cox regression, 25.2% (0.01–44.0%) using MSM, 20.7% (1.7–37.6%) using the g-formula, 26.7% (8.7–41.1%) using parametric TMLE, and 35.3% (21.7–46.6%) using TMLE with SuperLearner (Figure 2).

**Figure 2:**
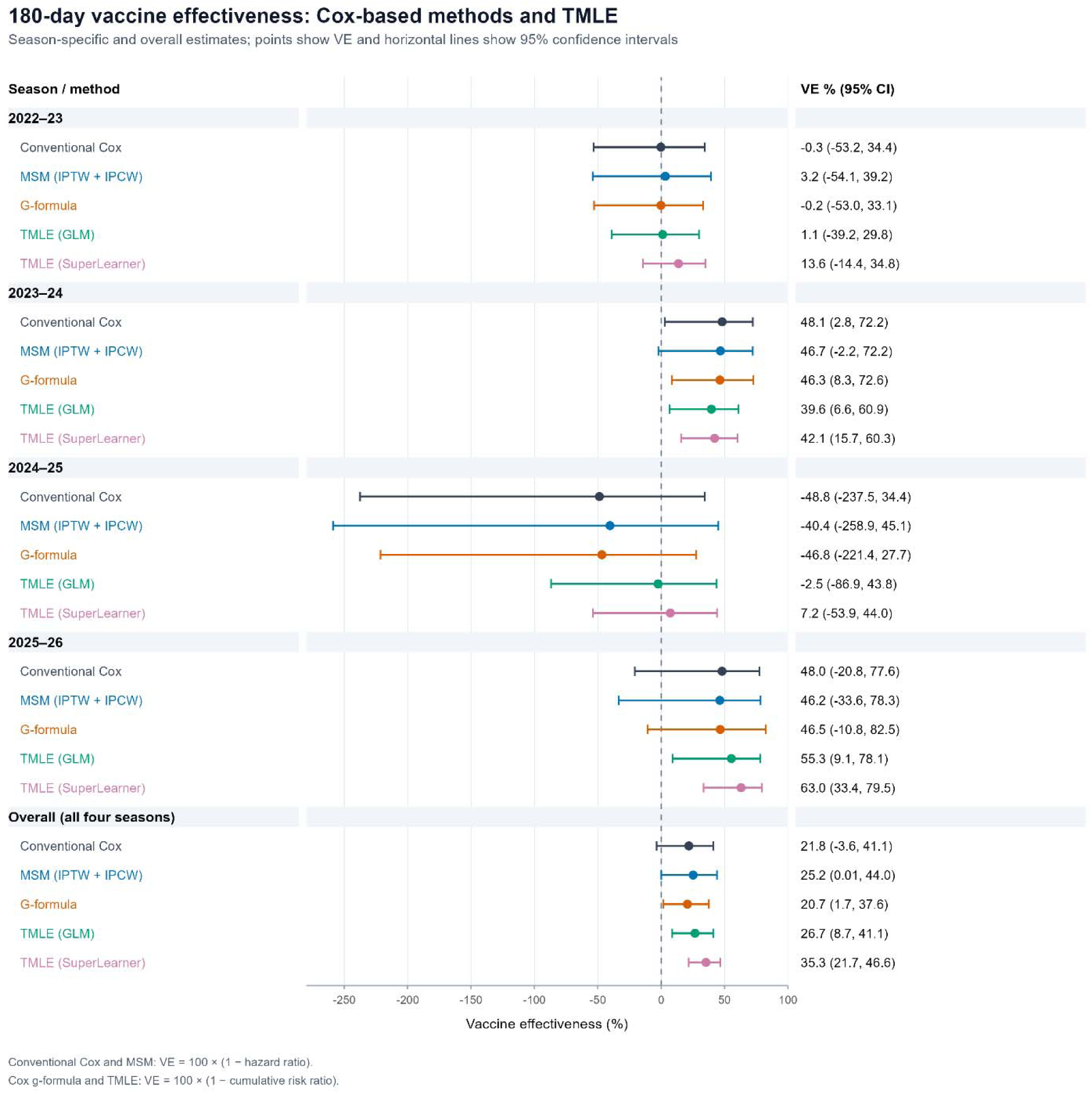
COVID-19 vaccine effectiveness against symptomatic SARS-CoV-2 infection 180 days post vaccine rollout, 2022–2026

**Table 3.** Descriptive summary by COVID-19 vaccination status and vaccine effectiveness over 180 days following updated vaccine rollout, 2022– 2026.

| **Vaccination period** | **Vaccination status** | **No. of participant<sup>1</sup>** | **Observation days, median [IQR]<sup>2</sup>** | **No. of cases** | **Incidence per 1,000 person-days (95% CI)<sup>2</sup>** | **Crude VE, % (95% CI)<sup>2,3</sup>** | **Baseline-adjusted VE, % (95% CI)<sup>2,3</sup>** |
|---|---|---|---|---|---|---|---|
| 2022–23 | Vaccinated | 462 | 127 [85, 153] | 57 | 1.06 (0.80, 1.37) | −1.7 (−49.5, 30.8) | 1.9 (−44.7, 33.5) |
|  | Unvaccinated | 874 | 100 [37, 181] | 81 | 0.88 (0.70, 1.10) |  |  |
| 2023–24 | Vaccinated | 528 | 128 [101, 149] | 24 | 0.38 (0.24, 0.56) | 29.7 (−18.1, 58.2) | 40.7 (−2.8, 65.8) |
|  | Unvaccinated | 1045 | 117 [46, 181] | 65 | 0.56 (0.43, 0.71) |  |  |
| 2024–25 | Vaccinated | 608 | 120 [95, 136] | 19 | 0.27 (0.16, 0.43) | 10.0 (−113.6, 62.1) | −2.2 (−136.3, 55.8) |
|  | Unvaccinated | 1184 | 119 [57, 181] | 31 | 0.22 (0.15, 0.31) |  |  |
| 2025–26 | Vaccinated | 459 | 118 [95, 136] | 12 | 0.23 (0.12, 0.40) | 60.4 (9.2, 82.7) | 58.5 (2.0, 82.5) |
|  | Unvaccinated | 1074 | 181 [66, 181] | 52 | 0.38 (0.28, 0.49) |  |  |
| All periods | Vaccinated | 951 | 238 [136, 345] | 112 | 0.47 (0.39, 0.56) | 20.5 (−4.0, 39.3) | 23.6 (−0.4, 41.9) |
|  | Unvaccinated | 1482 | 295 [181, 461] | 229 | 0.47 (0.41, 0.53) |  |  |

<sup>1</sup>Participants could contribute to both vaccination categories because vaccination status was time-varying.
<sup>2</sup>IQR, interquartile range; CI, confidence interval; VE, vaccine effectiveness.
<sup>3</sup>VE was calculated as (1 − hazard ratio) × 100 using Cox regression with household-clustered robust standard errors. Pooled crude estimates adjust for vaccination period only; baseline-adjusted estimates additionally account for age, sex, number of comorbidities and number of children in the household, but not prior vaccination or infection histories.

Season-specific evidence of protection was strongest in 2023–24 and 2025–26, where 89 and 64 infections were recorded, respectively. In 2023–24, VE was 48.1% (95% CI: 2.8–72.2%) using Cox regression, 46.7% (−2.2–72.2%) using MSM, 46.3% (8.3–72.6%) using the g-formula, 39.6% (6.6–60.9%) using parametric TMLE, and 42.1% (15.7–60.3%) using TMLE with SuperLearner. In 2025–26, corresponding estimates were 48.0% (−20.8–77.6%), 46.2% (−33.6–78.3%), 46.5% (−10.8–82.5%), 55.3% (9.1–78.1%), and 63.0% (33.4–79.5%). Point estimates suggested protection across methods in both the 2023–24 and 2025–26, but confidence intervals excluded the null for four methods in 2023–24 and only the two TMLE approaches in 2025–26.

Estimates for 2022–23 and 2024–25 were uncertain, with confidence intervals including the null across all five methods. In 2022–23, 138 infections were recorded, but VE estimates ranged from −0.3% to 13.6%, suggesting limited observed protection. In 2024–25, only 50 infections were recorded, and VE estimates ranged from −48.8% to 7.2%, with wide confidence intervals. The small number of infections in 2024–25 may have limited statistical power and precision.

### Vaccine effectiveness within 300 days after vaccine rollout

Extending follow-up to 300 days after the annual vaccination rollout date allowed inclusion of 436 symptomatic SARS-CoV-2 infections across all four periods (Table 4). Overall point estimates for VE over 300 days were slightly lower than those over 180 days, suggesting waning in VE over time. Overall crude incidence was 0.35 per 1,000 vaccinated person-days (95% CI: 0.30–0.41) and 0.38 (0.34–0.43) per 1,000 unvaccinated person-days. Across all four vaccination periods, VE estimated using Cox regression was 20.7% (95% CI: −1.6–38.1%) before adjustment for individual and household characteristics and 24.7% (3.3–41.4%) after adjustment for baseline characteristics alone. After accounting for prior vaccination and infection histories, VE pooled across all periods was 19.4% (95% CI: −4.4–37.8%) using conventional Cox regression, 21.3% (−2.5–39.6%) using MSM, 18.1% (−1.7–35.3%) using the g-formula, 24.1% (8.0–37.4%) using parametric TMLE, and 31.4% (19.1–41.8%) using TMLE with SuperLearner (Figure 3).

**Figure 3:**
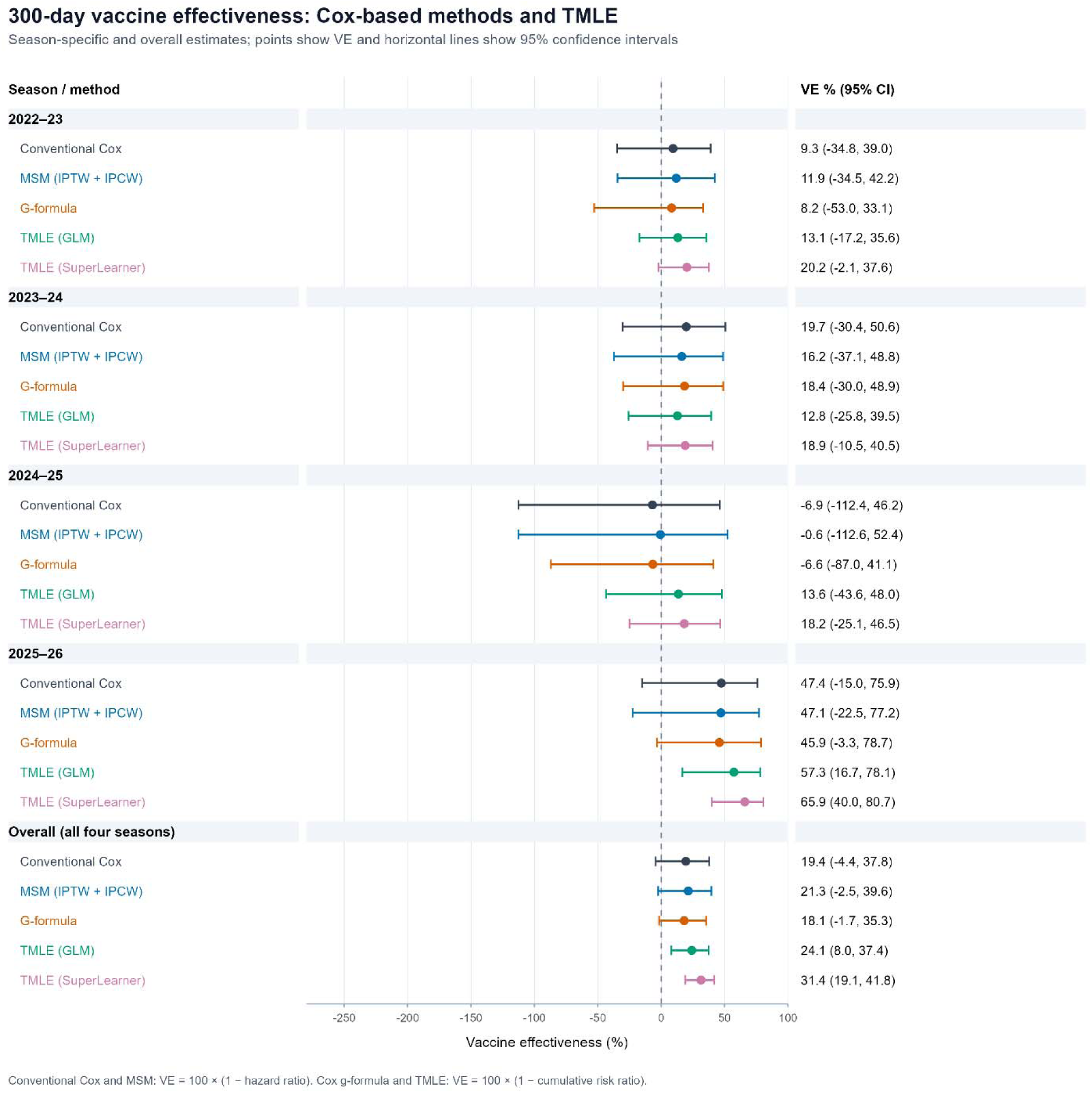
COVID-19 vaccine effectiveness against symptomatic SARS-CoV-2 infection 300 days post vaccine rollout, 2022–2026

**Table 4.** Descriptive summary by COVID-19 vaccination status and vaccine effectiveness over 300 days following updated vaccine rollout, 2022– 2026.

| **Vaccination period** | **Vaccination status** | **No. of participant<sup>1</sup>** | **Observation days, median [IQR]<sup>2</sup>** | **No. of cases** | **Incidence per 1,000 person-days (95% CI)<sup>2</sup>** | **Crude VE, % (95% CI)<sup>2,3</sup>** | **Baseline-adjusted VE, % (95% CI)<sup>2,3</sup>** |
|---|---|---|---|---|---|---|---|
| 2022–23 | Vaccinated | 492 | 237 [170, 270] | 73 | 0.70 (0.55, 0.89) | 7.3 (−32.5, 35.1) | 10.7 (−28.3, 37.8) |
|  | Unvaccinated | 874 | 100 [37, 301] | 97 | 0.76 (0.61, 0.92) |  |  |
| 2023–24 | Vaccinated | 549 | 247 [210, 268] | 53 | 0.43 (0.32, 0.56) | 20.0 (−27.7, 49.8) | 32.7 (−10.5, 59.0) |
|  | Unvaccinated | 1045 | 117 [46, 301] | 72 | 0.42 (0.33, 0.53) |  |  |
| 2024–25 | Vaccinated | 624 | 237 [214, 256] | 27 | 0.19 (0.13, 0.28) | 23.4 (−44.7, 59.5) | 16.6 (−54.0, 54.9) |
|  | Unvaccinated | 1184 | 119 [57, 301] | 43 | 0.21 (0.15, 0.28) |  |  |
| 2025–26 | Vaccinated | 471 | 236 [210, 255] | 14 | 0.13 (0.07, 0.22) | 51.5 (3.5, 75.6) | 52.9 (2.4, 77.3) |
|  | Unvaccinated | 1074 | 301 [66, 301] | 57 | 0.28 (0.21, 0.36) |  |  |
| All periods | Vaccinated | 977 | 475 [255, 688] | 167 | 0.35 (0.30, 0.41) | 20.7 (−1.6, 38.1) | 24.7 (3.3, 41.4) |
|  | Unvaccinated | 1482 | 393 [224, 673] | 269 | 0.38 (0.34, 0.43) |  |  |

<sup>1</sup>Participants could contribute to both vaccination categories because vaccination status was time-varying.
<sup>2</sup>IQR, interquartile range; CI, confidence interval; VE, vaccine effectiveness.
<sup>3</sup>VE was calculated as (1 − hazard ratio) × 100 using Cox regression with household-clustered robust standard errors. Pooled crude estimates adjust for vaccination period only; baseline-adjusted estimates additionally account for age, sex, number of comorbidities and number of children in the household, but not prior vaccination or infection histories.

Season-specific evidence of protection at 300 days was strongest in 2025–26, during which 71 infections occurred. VE was 47.4% (95% CI: −15.0–75.9%) using Cox regression, 47.1% (−22.5–77.2%) using MSM, 45.9% (−3.3–78.7%) using the g-formula, 57.3% (16.7–78.1%) using parametric TMLE, and 65.9% (40.0– 80.7%) using SuperLearner TMLE. Estimates were similar to those at 180 days, with protective point estimates across methods.

VE estimates for 2022–23, 2023–24, and 2024–25 remained uncertain, with 170, 125, and 70 infections observed, respectively. In 2022–23, VE ranged from 8.2% to 20.2%. In 2023–24, estimates ranged from 12.8% to 19.7%, attenuated relative to the 180-day estimates. In 2024–25, estimates ranged from −6.9% to 18.2%.

Sensitivity analyses using pooled logistic regression yielded VE estimates similar to the primary Cox-based analyses across all four periods and in the pooled analysis (Table S3).

### Comparison of modeling approaches

VE estimates from Cox models without adjustment for individual and household characteristics were slightly lower than those adjusted for baseline characteristics alone. However, further adjustment for prior vaccination and infection histories did not consistently yield higher VE estimates. Conventional Cox regression, MSM, and the g-formula generally produced similar VE point estimates across periods and follow-up windows, whereas TMLE showed higher overall estimates and narrower confidence intervals, regardless of models used. Pooled logistic sensitivity analyses closely reproduced the corresponding Cox-based estimates. The approaches differed in how they incorporated measured confounders, their computational requirements, and their effect measures: Cox regression and MSM estimated hazard-based VE, while the g-formula and TMLE estimated cumulative-risk-based VE (Table S4).

## Discussion

In this prospective household cohort, we evaluated COVID-19 vaccine effectiveness against symptomatic SARS-CoV-2 infection across four vaccination periods during the Omicron era, when most individuals had already acquired immunity through prior vaccination, infection, or both. Across all periods, adjusted estimates suggested modest overall protection against predominantly mild-to-moderate symptomatic infection over 180 days (VE range: 20.7–35.3%) and 300 days (18.1–31.4%). Annual estimates suggested protection in 2023–24 and 2025–26 over 180 days, while estimates for 2022–23 and 2024–25 were uncertain. The lower estimates at 300 days were consistent with possible waning of protection. At 300 days, estimates were attenuated as compared with those over 180 days. These findings suggest that updated COVID-19 vaccination continues to provide additional protection against symptomatic SARS-CoV-2 infection despite substantial preexisting population immunity.

VE variations across periods can be explained by changes in dominant Omicron lineages, vaccine formulations, and increasing population-level immunity, including among individuals who did not receive the updated vaccine and those with limited documented infection histories, in part due to asymptomatic infections. The low estimates in 2022–23 are consistent with reports of limited protection against infection following bivalent vaccination, particularly during subsequent XBB circulation^3,25–27^. Stronger protection observed in 2023–24 likely reflects improved antigenic matching between circulating XBB-lineage variants and the monovalent XBB-based vaccine and was consistent with other studies^1,2,8,28^.

Protection was also suggested in 2025–26, whereas estimates for 2024–25 remained uncertain, with fewer infections limiting precision. Higher VE estimates over 180 days compared with 300 days are consistent with waning protection against symptomatic infection^25,29–32^. These findings emphasize interpreting annual VE within the epidemic and immune context and evaluating protection against symptomatic infection in addition to hospitalization and severe disease.

The interpretation of COVID-19 VE has changed considerably since the introduction of the first COVID-19 vaccines. Unlike the early pandemic, when vaccines were introduced into a largely immunologically naïve population, updated vaccines are now administered to individuals with heterogeneous immune histories. VE estimates in this context represent the incremental protection associated with receiving an updated vaccine relative to the protection already present among individuals who did not receive that formulation, rather than the total protection conferred by COVID-19 vaccination. Our findings are best interpreted within a repeat vaccination effect framework, in which cumulative vaccination and infection histories shape observed VE over time^16,18–21,33^. Prior vaccination may reduce opportunities to acquire infection-induced immunity by preventing infection, whereas individuals who were less frequently vaccinated may have accumulated immunity through repeated infections^12,13^. This phenomenon, often referred to as infection blocking, may contribute to smaller differences in susceptibility between currently vaccinated and unvaccinated individuals^14^. Higher crude incidence among vaccinated participants in some periods may reflect confounding by prior vaccine and viral exposure, differential infection risk, and health-seeking behavior rather than an adverse effect of vaccination. Modest VE estimates in populations with substantial preexisting immunity should not necessarily be interpreted as evidence of limited biological protection or diminishing benefits of repeated vaccination.

Although the magnitude of VE against mild-to-moderate symptomatic SARS-CoV-2 infection was modest, its public health importance should be considered in relation to the underlying incidence of infection. SARS-CoV-2 continues to circulate widely, and individuals may experience multiple infections over relatively short periods^34–36^. Even modest relative reductions in infection risk can translate into substantial numbers of infections averted when the underlying incidence is high. For example, a VE of 25% in a population with a cumulative infection risk of 20% would correspond to approximately 50 infections averted per 1,000 vaccinated individuals. Although individual episodes of mild-to-moderate illness may not require hospitalization, their cumulative burden may be substantial, including healthcare utilization, absenteeism from work and school, reduced productivity, and potential post-acute health consequences^37^. Preventing symptomatic infections may also reduce opportunities for onward transmission within households and communities. Evaluations of COVID-19 vaccination that focus primarily on hospitalization and severe disease may therefore underestimate the broader public health benefits associated with preventing more frequent, less severe illnesses.

Estimating VE during the Omicron era presents substantial methodological challenges as most individuals have already developed some immunity via prior infection and/or repeated vaccination, and in rapidly evolving variants further complicate VE estimation^1–3,8,25,38,39^. Prior infection and vaccination histories can act as time-varying confounders, as they may influence both subsequent vaccination decisions and infection risk^15,21,23^. Conventional Cox regression, MSM, and the g-formula generally yielded similar VE estimates, whereas TMLE produced higher overall point estimates and narrower confidence intervals. Differences in VE estimates may reflect how each approach accounts for confounding by baseline covariates and natural and vaccine-derived immunity, as well as differences in effect measures and model specifications: Cox regression and MSM estimated hazard-based VE, whereas the g-formula and TMLE estimated cumulative risk VE. Incorportation of SuperLearner within TMLE may accommodate nonlinear relationships and interactions more flexibly than prespecified regression models. TMLE’s double robustness does not guarantee unbiased estimation if both the exposure and outcome models are misspecified or if other identifying assumptions are violated. Sparse events, limited exposure overlap, and finite-sample instability may also contribute to differences. However, differences in point estimates and precision do not establish the superiority of any individual approach. Model complexity should be guided by the research question, confounding structure, available data and resources.

Key strengths of this study include its prospective design with active surveillance and PCR-confirmed outcomes, detailed vaccination and infection histories, and the ability to evaluate multiple periods with evolving vaccine formulations and variants. Unlike studies relying primarily on medically attended illnesses, our household-based surveillance enabled the evaluation of vaccine protection against symptomatic infections that might otherwise not be captured in healthcare-based surveillance. The longitudinal design also enabled us to account for cumulative vaccination and documented infection histories over multiple vaccination periods. This study also has limitations. Sample size and event counts were limited in some periods, particularly 2022–23 and 2024–25, resulting in increased uncertainty of estimates. Residual confounding and misclassification of prior infection history remain possible, including incomplete capture of asymptomatic infections despite adjustment, and heterogeneity in immune responses or differences in immune waning over time.

In conclusion, updated COVID-19 vaccination continued to provide additional protection against symptomatic SARS-CoV-2 infection in a population with substantial preexisting immunity. Although VE against mild-to-moderate symptomatic infection was modest, the high frequency of SARS-CoV-2 infection may translate these relative reductions into meaningful population-level benefits. As SARS-CoV-2 continues to evolve, future vaccination strategies should consider the incremental protection provided by updated vaccines, the duration of protection, the evolving population immune landscape, and the absolute burden of illness averted. Integrating longitudinal immunological and epidemiological data may further improve our understanding of vaccine protection and inform future COVID-19 vaccination strategies.

## Ethics Approval Statement

The University of Michigan Institutional Review Board gave ethical approval for this work.

Patient consent statement

All patients consented to participate in the study. Acknowledgements: We would like to thank all individuals for their participation in the HIVE study.

## Data and code availability

All data associated with the study will be available upon request. All original code is deposited at GitHub: link to add and is publicly available.

## Data Availability

All data associated with the study will be available upon request. All original code is deposited at GitHub

