## Supplemental materials for "Estimating COVID-19 vaccine effectiveness within populations with varied immune histories: a comparative cohort study using conventional and causal inference approaches"

### Supplemental Methods

#### Conventional Cox Proportional Hazard Regression

We estimated season-specific and overall hazard ratios (HRs) for symptomatic PCR-confirmed SARS-CoV-2 infection using Cox proportional hazards regression. Analyses were conducted separately for the 2022–23, 2023–24, 2024–25, and 2025–26 respiratory virus seasons and pooled across all four seasons, with follow-up windows of 180 and 300 days. Follow-up began at seasonal vaccine rollout and ended at the earliest of first symptomatic infection, loss to follow-up, or completion of the analysis window.

We applied the following model:

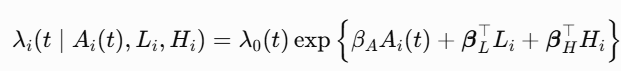

where A_i_(t) denoted current-season vaccination status for participant i at time t. Participants contributed unvaccinated person-time before vaccination and vaccinated person-time thereafter. L_i_ denoted baseline covariates and H_i_ denoted prior infection and vaccination histories measured at the season-specific reference date. Baseline covariates included within L_i_ included age, sex, number of high-risk conditions, and number of children in the household. Prior exposure histories included indicators of any prior SARS-CoV-2 infection or COVID-19 vaccination and the corresponding numbers of infections and vaccinations. The conventional model was:

We also fit pooled models that included data across all study seasons along with a fixed effect for season. Confounding was addressed by directly adjusting for measured covariates in the outcome model. Household-clustered robust standard errors accounted for dependence within households, including repeated observations from participants contributing to multiple seasons. HRs were calculated as exp(β_A_), and VE as: VE=(1−exp(β_A_))×100.

#### Inverse probability of censoring weighting (IPCW)

To account for potential informative censoring due to withdrawal and loss to follow-up, we estimated inverse probability of censoring weights. Censoring models used Cox regression to estimate the probability of remaining uncensored. Denominator models included vaccination status, baseline covariates, and prior exposure histories. Numerator models included vaccination status; pooled numerator models additionally included study season.

#### Inverse probability of treatment weighting (IPTW)

Inverse probability of treatment weights were estimated to address measured predictors of current-season vaccination. Treatment models were fitted using pooled logistic regression, where the outcome was receipt of the first current-season vaccine dose on a given day among participants who had not yet received that dose. The denominator model included prior vaccination history, prior SARS-CoV-2 infection history, baseline covariates, and day of follow-up. The numerator model included age, sex, and day of follow-up. Pooled treatment models additionally incorporated study season.

G-formula model?

#### Targeted maximum likelihood estimation (TMLE)

Targeted maximum likelihood estimation was used to estimate the causal risk ratio as a doubly robust estimator combining outcome regression and exposure modeling^1^. In the non-parametric analysis, parameters for the outcome and treatment mechanisms were estimated using machine-learning algorithms implemented through an ensemble learning framework (SuperLearner)^2^. Specifically, candidate learners included generalized linear and additive models (SL.glm, SL.glm.interaction, SL.logreg, SL.gam, SL.earth), regularized regression approaches (SL.glmnet, SL.lasso, SL.ridge, SL.biglasso, SL.leekasso), tree-based and ensemble methods (SL.rpart, SL.rpartPrune, SL.randomForest, SL.ranger, SL.gbm, SL.ipredbagg, SL.cforest), kernel and distance-based methods (SL.knn, SL.kernelKnn, SL.ksvm, SL.svm), neural network–based approaches (SL.nnet), Bayesian and semi-Bayesian models (SL.bayesglm, SL.bartMachine), discriminant analysis methods (SL.lda, SL.qda), and additional regression and model selection procedures (SL.lm, SL.loess, SL.polymars, SL.speedglm, SL.speedlm, SL.step, SL.step.forward, SL.step.interaction, SL.stepAIC). Simple benchmark learners (SL.mean, SL.nnls) were also included to stabilize ensemble performance. IPCW was incorporated to account for censoring. For the parametric TMLE specification, we used logistic regression for both the outcome and treatment models, including the same covariates specified in the conventional regression and marginal structural models. This allowed assessment of sensitivity to model specification and facilitated comparison with regression-based approaches. TMLE analyses were conducted using the “tmle” package in R^1^.

#### Pooled logistics

As a sensitivity analysis, we replaced the Cox outcome models in conventional regression, MSM, and g-formula analyses with pooled logistic models. Follow-up was represented by person-day intervals. Y_it_ indicated symptomatic infection on day t, conditional on remaining event-free and under observation at the start of that interval. The conventional model was:

logit{P(Y_it_=1∣Y_i,t−1_=0,A_it_,L_i_,H_it_)}=β_0_(t)+β_1_A_it_+β_2_^⊤^L_i_+β_3_^⊤^H_it_

Time was modeled using a natural spline with five degrees of freedom. Pooled analyses additionally included a fixed effect on study season. Household-clustered robust standard errors were used for conventional and MSM models. For MSM, the pooled logistic outcome model used the same joint treatment and censoring weights as the Cox analysis.

### Supplemental Tables and Figures

Table S1. Participant eligibility and sequential exclusions by respiratory virus season

| **Eligibility or exclusion step** | **2022–23** | **2023–24** | **2024–25** | **2025–26** |
| --- | --- | --- | --- | --- |
| **Enrolled in HIVE during the season** | **990** | **1,125** | **1,256** | **1,113** |
| Excluded: self-reported vaccination during the season with no other source of verification | 73 | 66 | 71 | 37 |
| Excluded: self-reported vaccination within 60 days before vaccine rollout, without documented vaccination during the current vaccination period | 5 | 4 | 0 | 0 |
| Excluded: **documented** vaccination within 60 days before vaccine rollout, without documented vaccination during the current vaccination period | 37 | 9 | 1 | 2 |
| **Final analytic cohort** | **875** | **1,046** | **1,184** | **1,074** |
| Current-season vaccinated | 526 | 565 | 632 | 475 |
| Current-season unvaccinated | 349 | 481 | 552 | 599 |

Table S2. Seasonal COVID-19 vaccine rollout dates used to define the start of follow-up

| **Respiratory virus season** | **SARS-CoV-2 vaccine rollout date** |
| --- | --- |
| 2022–23 | August 31, 2022 |
| 2023–24 | September 11, 2023 |
| 2024–25 | August 22, 2024 |
| 2025–26 | August 27, 2025 |

Table S3: Sensitivity analyses using pooled logistic outcome models

| **Follow-up** | **Season** | **Conventional pooled logistic¹** | **Pooled logistic MSM¹** | **Pooled logistic g-formula²** |
| --- | --- | --- | --- | --- |
| 180 days | **Overall** | 21.8 (−3.7, 41.1) | 25.1 (−0.05, 44.0) | 20.7 (1.8, 37.6) |
|  | 2022–23 | −0.3 (−53.5, 34.5) | 3.2 (−54.3, 39.3) | −0.3 (−39.5, 33.8) |
|  | 2023–24 | 48.0 (2.7, 72.2) | 46.8 (−2.1, 72.2) | 46.2 (8.0, 72.2) |
|  | 2024–25 | −48.2 (−234.2, 34.2) | −40.3 (−255.8, 44.7) | −46.3 (−249.0, 29.7) |
|  | 2025–26 | 47.9 (−21.1, 77.6) | 46.2 (−34.1, 78.4) | 46.5 (−9.8, 82.5) |
| 300 days | **Overall** | 19.5 (−4.4, 37.9) | 21.4 (−2.5, 39.7) | 18.1 (−1.9, 35.4) |
|  | 2022–23 | 9.2 (−35.5, 39.1) | 12.0 (−34.6, 42.4) | 8.1 (−25.9, 36.1) |
|  | 2023–24 | 19.9 (−30.2, 50.7) | 16.6 (−36.5, 49.0) | 18.5 (−31.4, 48.7) |
|  | 2024–25 | −5.9 (−109.9, 46.6) | 0.4 (−109.8, 52.7) | −5.6 (−85.6, 42.2) |
|  | 2025–26 | 47.6 (−14.8, 76.0) | 47.4 (−21.9, 77.3) | 46.1 (−1.9, 78.8) |

Table S4. Comparison of modeling capabilities and practical considerations for seasonal vaccine effectiveness estimation

| **Modeling characteristic** | **Conventional Cox** | **MSM (weighted Cox)** | **Cox-based g-formula** | **Parametric TMLE (GLM)** | **SuperLearner TMLE** |
| --- | --- | --- | --- | --- | --- |
| Direct covariate adjustment in the outcome model | ✓ | — | ✓ | ✓ | ✓ |
| Exposure model used for confounding control | — | ✓ | — | ✓ | ✓ |
| Standardized cumulative risks estimated | — | — | ✓ | ✓ | ✓ |
| Time-varying vaccination accommodated in this analysis | ✓ | ✓ | ✓ | — | — |
| Doubly robust estimation¹ | — | — | — | ✓ | ✓ |
| Nonlinear covariate relationships and interactions accommodated² | △ | △ | △ | △ | ✓ |
| Treatment–confounder feedback can be addressed using a longitudinal implementation³ | — | ✓ | ✓ | ✓ | ✓ |
| Informative censoring addressed through IPCW in this analysis | — | ✓ | — | — | — |
| Unmeasured confounding eliminated | — | — | — | — | — |

✓ = supported; △ = conditional or implementation-dependent; — = not a property of the approach used here.

| **Practical consideration or study finding** | **Conventional Cox** | **MSM (weighted Cox)** | **Cox-based g-formula** | **Parametric TMLE (GLM)** | **SuperLearner TMLE** |
| --- | --- | --- | --- | --- | --- |
| Primary effect measure in this study | HR | HR | RR | RR | RR |
| Ease of communicating the effect measure | Moderate: hazard | Moderate: weighted hazard | High: cumulative risk | High: cumulative risk | High: cumulative risk |
| Ease of explaining the estimation procedure | High | Moderate | Moderate | Lower | Lower |
| Computational demand in this implementation | Lower | Moderate | Higher with bootstrap | Moderate | Higher with cross-validation |
| Additional statistical expertise required | Lower | Moderate–high | Moderate–high | High | High |
| Implementation outside R⁴ | Widely available | Standard weighting and Cox tools widely available | Possible through survival prediction and standardization | More specialized | More specialized |
| Precision observed in this study⁵ | Generally wider CIs | Generally wider CIs | Variable; some bootstrap instability | Generally narrower CIs | Generally narrower CIs |
| Susceptibility to residual measured confounding⁶ | Depends on outcome-model adequacy | Depends on exposure-model adequacy and balance | Depends on outcome-model adequacy | Reduced reliance on either model alone | Reduced reliance on either model alone; flexible modeling |
| Important diagnostics | Functional form; proportional hazards | Covariate balance; overlap; weight distribution; proportional hazards | Outcome-model fit; prediction stability; bootstrap performance | Outcome and exposure fit; overlap | Learner performance; overlap; prediction stability |

**Footnotes**

¹ Double robustness means consistency if either the outcome or exposure model is correctly specified, subject to the other identifying and regularity assumptions. It does not protect against unmeasured confounding.

² Conventional and parametric approaches can include nonlinear terms and interactions when explicitly specified. SuperLearner’s flexibility depends on the candidate learners included.

³ Longitudinal MSM, g-formula, and TMLE require appropriately measured and updated histories to address treatment–confounder feedback. Standard Cox adjustment does not generally resolve confounding by covariates affected by earlier treatment.

⁴ This row describes implementation feasibility, not verified availability of a particular software package. Dedicated TMLE and ensemble-learning implementations require software-specific checking.

⁵ Precision describes the observed results from the analysis, not an inherent ranking of methods. Narrower confidence intervals do not establish lower bias or greater accuracy.

⁶ All approaches require adequate measurement of confounders and sufficient exposure overlap. Residual confounding cannot be determined from agreement among estimates alone.

Figure S1: Kaplan–Meier curves of symptomatic SARS-CoV-2 infection-free survival by vaccination status

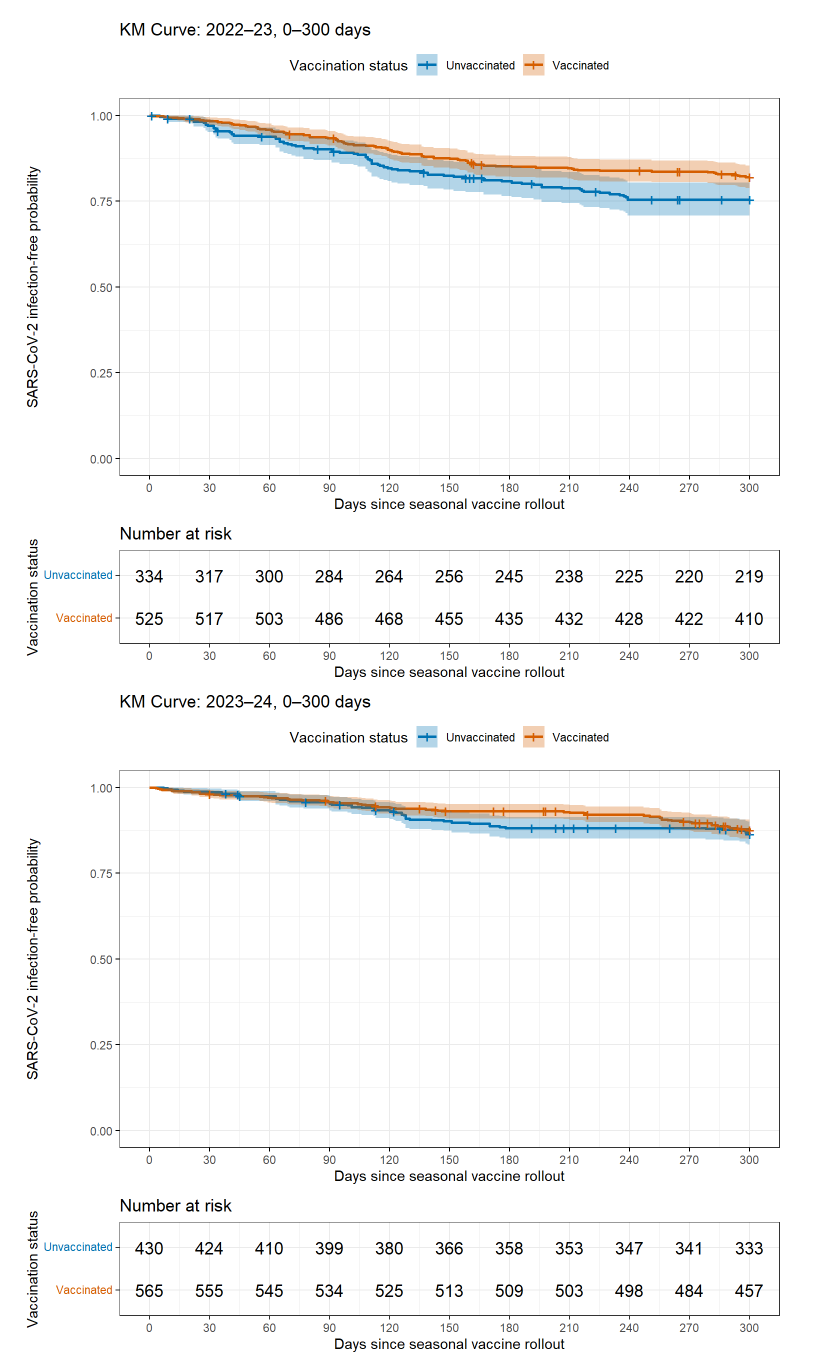

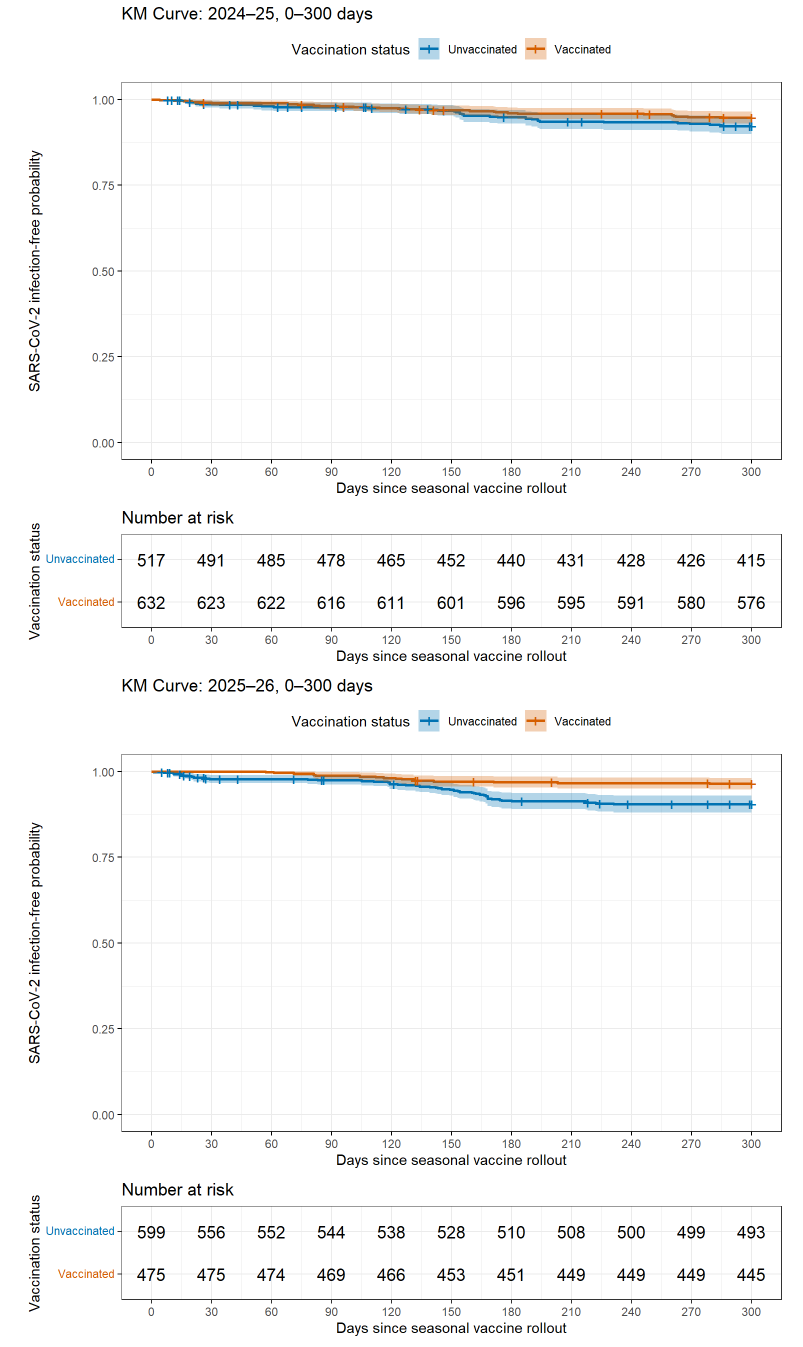
